# Transdiagnostic genetic overlap between psychiatric disorders and heart failure: internalising liability beyond cardiometabolic and lifestyle risk factors

**DOI:** 10.64898/2026.11.28.26369184

**Authors:** Jiqiu Hou, Liqiang Zhan, Junqing Wang, Yuze Ma, Haibin Zhao, HERMES Consortium

## Abstract

**Background:** Psychiatric disorders are associated with heart failure (HF), most strongly at the genetic level for attention-deficit/hyperactivity disorder (ADHD). Whether this shared liability is independent of cardiometabolic risk factors, and which cardiac phenotypes it involves, is unclear.

**Methods:** Using European-ancestry GWAS summary statistics, we modelled an internalising factor (INT: depression, post-traumatic stress disorder [PTSD], anxiety) and a psychotic factor with genomic structural equation modelling, analysed ADHD separately, and estimated associations with HF and its non-ischaemic subtypes, dilated and hypertrophic cardiomyopathy, coronary artery disease (CAD) and cardiac imaging traits, adjusted for seven genetically indexed risk factors. Univariable, reverse and exploratory multivariable Mendelian randomization (MR) complemented these analyses.

**Results:** INT was genetically correlated with HF (*r_g_* = 0.30), non-ischaemic HF (0.28) and CAD (0.27), weakly with dilated cardiomyopathy, and not with hypertrophic cardiomyopathy or cardiac structure. In a joint model, adjustment for seven risk factors attenuated INT–HF by 31% (β 0.23 to 0.16, P = 0.007) and ADHD–HF by 88% (β 0.28 to 0.03, P = 0.72); for CAD, by 22% and 100%. In multivariable MR with weak conditional instruments, depression, PTSD and anxiety remained associated with HF (OR 1.08–1.10 per doubling of odds), but ADHD did not (OR 1.03, P = 0.09).

**Limitations:** European ancestry only; statistical attenuation is not mediation; weak conditional instruments limit multivariable MR.

**Conclusions:** Internalising genetic liability retains a conditional association with HF and CAD after adjustment for cardiometabolic and lifestyle risk factors, whereas the ADHD–HF association is largely attenuated by them.

**Highlights:**

- Internalising liability is genetically linked to heart failure and coronary disease
- Seven risk factors largely attenuate the ADHD–heart failure genetic association
- Exploratory multivariable MR points the same way for depression, PTSD and anxiety
- Genetic overlap is weak for cardiomyopathies and not detected for cardiac structure
- SPATS2L eQTL association evidence is stronger in a heart-failure cohort than in GTEx

## 1. Introduction

Heart failure (HF) affected an estimated 64 million people worldwide in 2017 and is a leading cause of hospitalisation and death (Savarese et al., 2023). Depression, anxiety and post-traumatic stress disorder (PTSD) are common in people with HF and predict poor outcomes (Sokoreli et al., 2016), and across psychiatric diagnoses the risk of subsequent cardiovascular disease, including HF, is increased (Shen et al., 2023). Observational data alone cannot resolve whether these associations reflect shared biology, shared risk factors, or consequences of illness and treatment.

Genome-wide association studies (GWAS) allow these questions to be addressed at the level of inherited liability. Depression is genetically correlated with HF and other cardiovascular diseases, and this correlation is substantially attenuated after accounting for metabolic, lifestyle and psychosocial factors (Bergstedt et al., 2024). For PTSD, insomnia, smoking, alcohol dependence, waist-to-hip ratio and inflammatory markers partly mediate its genetic associations with cardiovascular diseases, including HF (Lukas et al., 2025). Mendelian randomization (MR) studies have suggested effects of several psychiatric disorders on HF (Chen et al., 2024), and for ADHD much of this effect appears to be mediated by BMI, type 2 diabetes, smoking and education (Zheng and Cai, 2025; Lin et al., 2026; Liu et al., 2026). Most recently, Yan et al. reported genetic correlations between five psychiatric disorders and HF, which were strongest for attention-deficit/hyperactivity disorder (ADHD; *r_g_* = 0.37) (Yan et al., 2026). That study did not adjust for risk factors, model the shared structure among psychiatric disorders, or compare HF with primary cardiomyopathies or coronary artery disease (CAD).

Three questions therefore remain open. First, psychiatric disorders are themselves highly genetically correlated and are organised into a small number of transdiagnostic factors (Grotzinger et al., 2022, 2026), so pairwise correlations largely re-measure the same liability; transdiagnostic factors have been related to broad physical-disease domains (Lawrence et al., 2026), but which dimension is shared with HF and its subtypes is unknown. Second, it is unclear whether the risk factors that appear to mediate the ADHD effect also account for the internalising overlap. A recent polygenic score study in three Northern European cohorts found that associations of ADHD liability with cardiometabolic diseases were strongly attenuated by body mass index (BMI) and smoking, whereas associations of depression liability were not (Bergstedt et al., 2026); this contrast has not been tested at the level of genome-wide genetic correlation. Third, HF is the end-stage of distinct aetiologies; comparing HF subtypes, primary cardiomyopathies, CAD and cardiac structure can characterise phenotype-dependent genetic overlap and generate hypotheses about the underlying pathways.

Our analyses were framed by a hierarchical, transdiagnostic model of psychiatric liability (Grotzinger et al., 2022, 2026) and a risk-factor pathway model in which psychiatric liability may influence HF through adiposity, smoking, socioeconomic position, glycaemia, blood pressure or inflammation. Here we used genomic structural equation modelling (genomic SEM) to model internalising and psychotic genetic factors and ADHD jointly with 12 cardiac phenotypes, quantified the contribution of seven risk factors, triangulated the findings with univariable, reverse and multivariable MR, and examined shared loci, including a descriptive comparison of left-ventricular eQTLs from non-diseased donors and a heart-failure cohort (Figure 1A).

**Figure 1.**
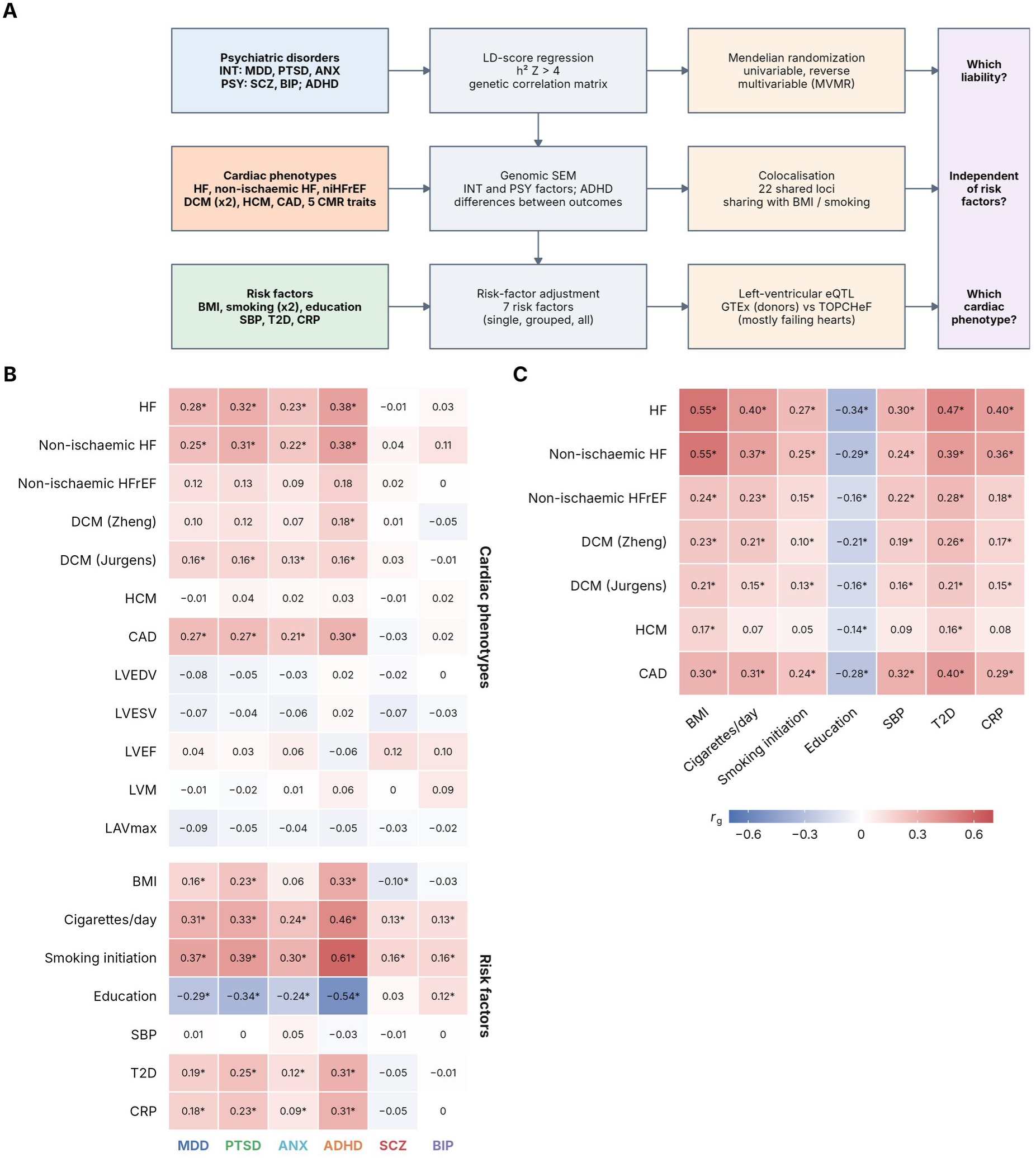
Study design and genetic correlations. (A) Data and analyses. (B) LDSC genetic correlations (*r_g_*) of six psychiatric disorders with 12 cardiac phenotypes and seven risk factors. (C) Genetic correlations of the risk factors with the seven cardiac disease outcomes. * Bonferroni-significant within each panel. niHFpEF and GLS were excluded (SNP-heritability Z < 4). CMR, cardiac magnetic resonance; DCM, dilated cardiomyopathy; HCM, hypertrophic cardiomyopathy; LAVmax, maximal left-atrial volume; LVEDV/LVESV, left-ventricular end-diastolic/end-systolic volume; LVEF, left-ventricular ejection fraction; LVM, left-ventricular mass; SBP, systolic blood pressure; T2D, type 2 diabetes.

## 2. Methods

### 2.1 Study design and data sources

We used publicly available GWAS summary statistics from participants of European ancestry (Supplementary Table S1). All contributing studies obtained ethical approval and informed consent; because only anonymised summary-level data were used, no additional ethical approval was required. The analysis plan (trait inclusion threshold, factor structure, outcomes, risk factors and multiple-testing thresholds) was specified before the corresponding analyses but was not publicly pre-registered. Psychiatric traits were major depressive disorder (MDD; Psychiatric Genomics Consortium [PGC] 2025, excluding 23andMe and UK Biobank) (Major Depressive Disorder Working Group of the Psychiatric Genomics Consortium, 2025), PTSD (PGC-PTSD, European ancestry) (Nievergelt et al., 2024), anxiety disorders (ANX; PGC; Strom et al., 2026), schizophrenia (SCZ; PGC wave 3; Trubetskoy et al., 2022), bipolar disorder (BIP; PGC, excluding UK Biobank and 23andMe) (O’Connell et al., 2025) and ADHD (38,691 cases, 186,843 controls; Demontis et al., 2023). Cardiac phenotypes were all-cause HF, non-ischaemic HF (niHF), and non-ischaemic HF with reduced (niHFrEF) and preserved (niHFpEF) ejection fraction from the HERMES consortium (Henry et al., 2025); dilated cardiomyopathy (DCM) from two GWAS that may share cohorts (Jurgens et al., 2024; Zheng et al., 2024); hypertrophic cardiomyopathy (HCM; 5,900 cases, 68,359 controls) (Tadros et al., 2025); CAD (CARDIoGRAMplusC4D European meta-analysis; Aragam et al., 2022); and six cardiac magnetic resonance (CMR) traits: left-ventricular end-diastolic and end-systolic volume (LVEDV, LVESV), ejection fraction (LVEF), mass (LVM), maximal left-atrial volume (LAVmax) and global longitudinal strain (GLS) (Zhao et al., 2023).

Risk factors were chosen a priori as established, genetically well-powered risk factors for HF that are also associated with psychiatric disorders: BMI (Pulit et al., 2019), cigarettes per day (CigDay) and smoking initiation (SmkInit; Liu et al., 2019), educational attainment (EDU; excluding 23andMe, N = 765,283; Okbay et al., 2022), systolic blood pressure (SBP; Evangelou et al., 2018), type 2 diabetes (T2D; DIAMANTE European ancestry, 80,154 cases and 853,816 controls; Mahajan et al., 2022) and C-reactive protein (CRP; N = 575,531) (Said et al., 2022).

CAD was treated as an outcome rather than a covariate because it is a disease on the causal pathway to HF. Psychosocial factors such as loneliness were not included because they are plausibly part of the internalising phenotype itself.

### 2.2 Heritability and genetic correlations

Summary statistics were restricted to HapMap3 SNPs, aligned to a common reference allele and analysed with multivariable linkage disequilibrium score regression (LDSC; Bulik-Sullivan et al., 2015) as implemented in GenomicSEM v0.0.5 (Grotzinger et al., 2019), using European LD scores from 1000 Genomes and excluding the major histocompatibility complex (MHC) region. For case–control traits the sum of effective sample sizes was used, so that SNP-heritabilities are on the observed scale; genetic correlations and standardised SEM estimates do not depend on this choice. Sample overlap is absorbed by the cross-trait LDSC intercepts. As pre-specified, traits were carried forward only if their SNP-heritability Z-score exceeded 4; niHFpEF (Z = 2.7) and GLS (Z = 3.7) did not meet this criterion.

### 2.3 Genomic structural equation modelling

We specified a two-factor measurement model on the genetic covariance matrix with an internalising factor (INT: MDD, PTSD, ANX) and a psychotic factor (PSY: SCZ, BIP), allowing the factors to correlate, estimated by diagonally weighted least squares with factor variances fixed to one. This structure was chosen a priori on the basis of published transdiagnostic models (Grotzinger et al., 2022). ADHD was analysed separately. For each cardiac outcome we estimated (i) the genetic correlation of each factor with the outcome; (ii) a multiple regression of the outcome on both factors, which gives the association of each factor conditional on the other; and (iii) the heterogeneity statistic Q_trait, which tests whether the disorders relate to the outcome only through the common factor (Grotzinger et al., 2022). Where Q_trait was significant, residual paths from individual disorders were examined as exploratory analyses.

To test whether the correlation of INT with one outcome differed from that with another, we fitted, for each of the 21 pairs of the seven disease outcomes, a model in which both correlations were free and a model in which they were constrained to be equal, on the standardised matrix, and compared them with a 1-df χ^2^ difference test (Bonferroni threshold P < 0.05/21).

### 2.4 Adjustment for risk factors

Risk factors were added as observed genetic variables to the regression model (outcome ∼ INT + PSY + risk factors), allowing them to correlate freely with both factors. Adjustment was performed for each risk factor separately (smoking as CigDay and SmkInit jointly), for three pre-defined groups (lifestyle/socioeconomic: BMI, CigDay, SmkInit, EDU; cardiometabolic: SBP, T2D; inflammation: CRP), and for all seven together, in models of HF, niHF, niHFrEF, both DCM studies and CAD. Attenuation was expressed as 1 − β_adjusted/β_unadjusted. The same models were fitted with ADHD as a third predictor (outcome ∼ INT + PSY + ADHD), with and without all risk factors; these joint-model comparisons were exploratory and are reported with nominal P values. This is statistical adjustment within a genetic covariance model; because the direction of effects between psychiatric liability and the risk factors is not specified, it does not partition effects into direct and mediated components.

### 2.5 Mendelian randomization

Two-sample MR used the same harmonised summary statistics, with effects reconstructed from Z-scores and (effective) sample sizes; we report odds ratios (OR) per doubling of the odds of the exposure (Supplementary Methods). Instruments were HapMap3 SNPs with P < 5×10^−8^, excluding palindromic SNPs and the MHC region, clumped at r^2^ < 0.001 within 10 Mb (1000 Genomes phase 3 European reference). The primary method was inverse-variance weighted (IVW) regression with multiplicative random effects (Burgess et al., 2013); MR-Egger (Bowden et al., 2015), weighted median (Bowden et al., 2016), weighted mode (Hartwig et al., 2017), approximate Steiger filtering (Hemani et al., 2017) and IVW after outlier removal were sensitivity analyses. Primary tests were MDD, PTSD, ANX and ADHD on the seven disease outcomes (Bonferroni over 28 tests); SCZ and BIP were secondary. Reverse MR tested HF, niHF and CAD as exposures (18 tests). Reporting follows STROBE-MR (Skrivankova et al., 2021; Supplementary Checklist).

Multivariable MR (MVMR; Sanderson et al., 2019) estimated the effect of each psychiatric exposure conditional on the lifestyle/socioeconomic group or on all seven risk factors, and of MDD and ADHD jointly with and without all seven risk factors, using the union of genome-wide significant instruments for all exposures, clumped jointly, and IVW estimation. Conditional F-statistics (Sanderson et al., 2021) assumed zero covariance between exposure effect estimates, which sample overlap may violate; MVMR was therefore treated as exploratory.

### 2.6 Locus-level analyses

Loci shared between each psychiatric disorder (MDD, PTSD, SCZ, BIP) and HF were identified by Bayesian colocalisation (coloc.abf; Giambartolomei et al., 2014) in 635 regions, defined as ±500 kb windows around genome-wide significant (P < 5×10^−8^) lead variants of either the psychiatric trait or HF and merged where overlapping, with default priors (p1 = p2 = 1×10^−4^, p12 = 1×10^−5^) and p12 = 5×10^−6^ as a sensitivity analysis. Loci with posterior probability of a shared variant (PP.H4) > 0.5 were retained as exploratory candidates (PP.H4 ≥ 0.8, stronger support) and assigned to evidence tiers based on PP.H4, credible-set size, expression or splicing QTL colocalisation with both traits (reported by gene and tissue), and colocalisation with BMI or smoking (Supplementary Methods). Local genetic correlation was estimated with LAVA (Werme et al., 2022) where testable, and lead variants were looked up in the DCM GWAS. Regional plots show linkage disequilibrium (r^2^) with the lead variant in 1000 Genomes European samples.

For 11 gene–locus pairs (9 unique genes) at the candidate loci we descriptively compared cis-eQTL associations in GTEx v8 left ventricle (non-diseased donors, N = 382; GTEx Consortium, 2020) with TOPCHeF left ventricle (Murray et al., 2026), a predominantly failing-heart cohort whose QTL model adjusted for disease group. An eQTL was considered detected if its smallest P in the window was < 1×10^−5^. We compared association z-scores, direction and pairwise colocalisation at the lead and top variants and ranked differences in eQTL strength descriptively among 290 genes in the same windows, without a formal test of a cross-resource difference (Supplementary Methods).

### 2.7 Software

Analyses were run in R 4.6.1 (GenomicSEM 0.0.5, lavaan 0.7.3, coloc 5, data.table, ggplot2). MR was implemented in R from first principles (code provided). All scripts and derived result tables are available at Zenodo (https://doi.org/10.5281/zenodo.24480647).

## 3. Results

### 3.1 Heritability and genetic correlations

All psychiatric and risk-factor traits and 12 of 14 cardiac traits met the heritability criterion (Supplementary Table S2). In pairwise analyses (Figure 1B), MDD, PTSD, ANX and ADHD were positively correlated with HF (*r_g_* 0.23–0.38), niHF (0.22–0.38) and CAD (0.21–0.30), more weakly with DCM (0.07–0.18), and not with HCM (|*r_g_*| ≤ 0.04) or CMR traits (|*r_g_*| ≤ 0.12). SCZ and BIP were essentially uncorrelated with HF (*r_g_* −0.01 and 0.03) and CAD. The same four disorders were correlated with the risk factors — most strongly ADHD with smoking initiation (*r_g_* = 0.61) and educational attainment (−0.54) — and the risk factors were in turn correlated with HF and CAD (Figure 1C). Cross-trait LDSC intercepts between psychiatric and cardiac traits were small (|intercept| ≤ 0.03; Supplementary Table S2b), although this does not quantify sample overlap.

### 3.2 An internalising factor carries the shared liability with HF

The two-factor model fitted well (CFI = 0.995, SRMR = 0.017; Figure 2A), with standardised loadings of 0.98 (MDD), 0.90 (PTSD) and 0.94 (ANX) on INT and 0.73 (SCZ) and 0.90 (BIP) on PSY, and a factor correlation of 0.57. INT was correlated with HF (*r_g_* = 0.30, SE 0.02, P = 1×10^−46^), niHF (0.28, P = 4×10^−22^) and CAD (0.27, P = 1×10^−58^), more weakly with DCM (Jurgens: 0.16; Zheng: 0.10) and niHFrEF (0.12), and not with HCM (0.02, P = 0.53) or any CMR trait (Figure 2B). PSY was not correlated with any disease outcome after correction. ADHD, shown for comparison, had a similar profile with larger correlations (HF 0.38, CAD 0.30; Figure 2B).

**Figure 2.**
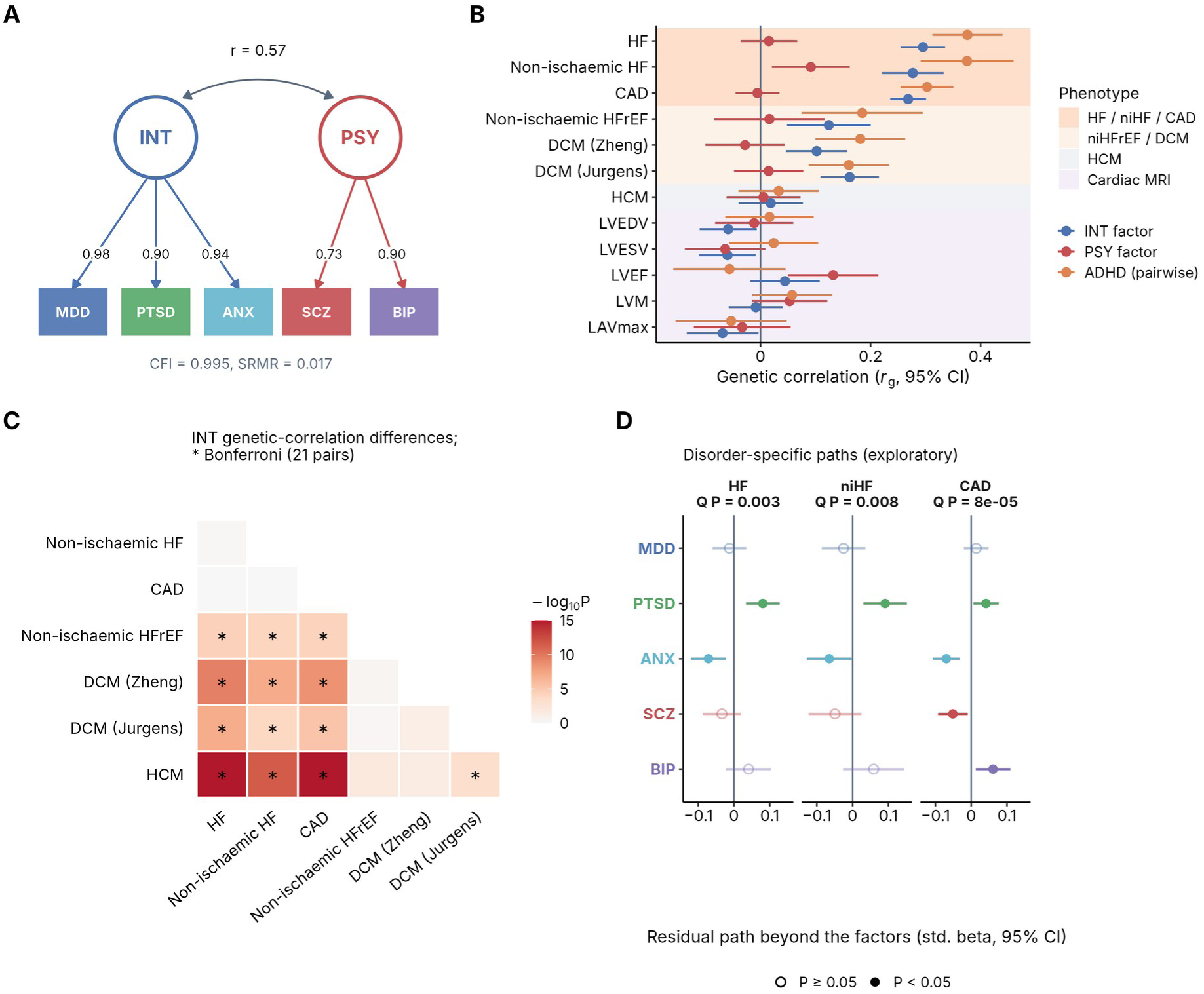
An internalising factor and its genetic correlation with cardiac phenotypes. (A) Two-factor genomic SEM with standardised loadings. (B) Genetic correlations (95% CI) of the internalising (INT) and psychotic (PSY) factors with 12 cardiac phenotypes, shown with the pairwise LDSC genetic correlation of ADHD for comparison; shading marks high, low and null tiers of disease outcomes and CMR traits. (C) Tests of equality of *r_g_*(INT, outcome) between pairs of disease outcomes (−log10 P; * Bonferroni-significant, 21 pairs). (D) Exploratory residual paths from individual disorders beyond the factors for outcomes where Q_trait rejected the common-pathway model (filled symbols, P < 0.05).

The outcomes formed three tiers. All nine comparisons between a high-tier outcome (HF, niHF, CAD) and a low-tier outcome (niHFrEF, both DCM studies) were significant after Bonferroni correction, as were comparisons of HF, niHF and CAD with HCM (P ≤ 3×10^−12^). HF, niHF and CAD did not differ significantly from one another (all P ≥ 0.68), nor did the low-tier outcomes (all P ≥ 0.06) (Figure 2C; Supplementary Table S4). Conditional on PSY, INT was associated with HF (β = 0.43, P = 5×10^−33^) and CAD (β = 0.41), whereas PSY conditional on INT was inversely associated with both (β = −0.23 and −0.24). After Bonferroni correction for 12 outcomes, the common-pathway model was rejected for HF (Q_trait P = 0.003) and CAD (P = 8×10^−5^), and nominally for niHF (P = 0.008) and LVM (P = 0.03); in exploratory residual-path models for HF, niHF and CAD, PTSD showed a modest positive association with HF beyond the factor (β = 0.08, P = 8×10^−4^) and ANX a modest inverse one (Figure 2D; Supplementary Table S5).

### 3.3 Risk-factor adjustment attenuates the ADHD association more than the internalising association

Individually, BMI attenuated the conditional INT–HF association by 37%, smoking by 35%, T2D by 32%, EDU by 29% and CRP by 24%, whereas SBP had almost no effect (2%); the lifestyle/socioeconomic group alone attenuated the association by 58% (Figure 3A, B). With all seven risk factors, the INT effect on HF fell from β = 0.43 to 0.17 (60% attenuation; P = 1×10^−4^) and on CAD from 0.40 to 0.21 (48%; P = 5×10^−9^). Associations with niHF (71%; P = 0.11), niHFrEF (88%) and DCM-Zheng (90%) were largely attenuated, whereas DCM-Jurgens retained a weaker association (46%; P = 0.03) (Supplementary Tables S6 and S12).

**Figure 3.**
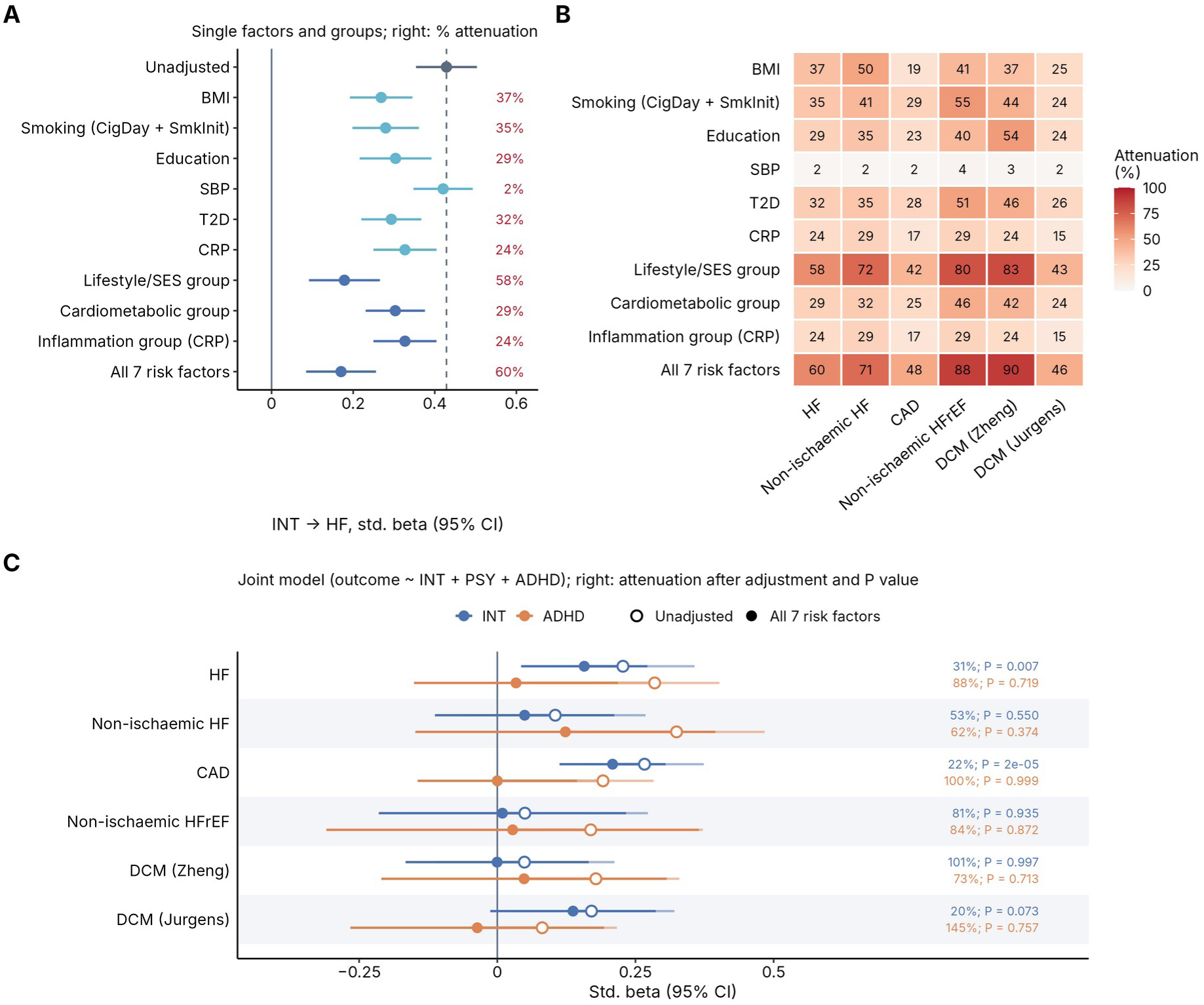
Risk-factor adjustment of the internalising and ADHD associations. (A) Effect of INT on HF (conditional on PSY; standardised β, 95% CI) unadjusted and after adjustment for each risk factor, each group (lifestyle/socioeconomic: BMI, cigarettes per day, smoking initiation, education; cardiometabolic: SBP, T2D; inflammation: CRP) and all seven; numbers give % attenuation. (B) Percentage attenuation of the INT effect for six outcomes. (C) INT and ADHD effects from the same joint model (outcome ∼ INT + PSY + ADHD) for six outcomes before (open) and after (filled) adjustment for all seven risk factors, with descriptive attenuation and P value after adjustment. Adjustment is statistical, not mediation.

Because this model did not include ADHD, INT and ADHD were compared in a joint model (outcome ∼ INT + PSY + ADHD; Figure 3C). ADHD remained associated with HF in this model (β = 0.28, P = 2×10^−6^) and with CAD (0.19). After adjustment for all seven risk factors, the ADHD effect fell by 88% for HF (β = 0.03, 95% CI −0.15 to 0.22, P = 0.72) and by 100% for CAD (P = 1.00), and no statistically significant conditional ADHD association was detected for any of the six outcomes (all P ≥ 0.37). In the same models INT was attenuated by 31% for HF (β 0.23 to 0.16, 95% CI 0.04–0.27; nominal P = 0.007) and by 22% for CAD (0.21, P = 2×10^−5^).

These percentages are descriptive and do not test whether attenuation differs between INT and ADHD.

### 3.4 Mendelian randomization

The number of independent instruments ranged from 21 (ADHD) to 122 (MDD), with mean F-statistics of 37–42 (Supplementary Table S9). In univariable IVW analyses (Figure 4A; Supplementary Table S7), genetic liability to MDD (OR 1.11, 95% CI 1.06–1.16, P = 5×10^−6^), PTSD (1.15, 1.08–1.21, P = 2×10^−5^) and ADHD (1.08, 1.03–1.13, P = 1.5×10^−3^; corrected P = 0.04) was associated with HF after Bonferroni correction, and ANX showed a nominal association (1.06, 1.01–1.12, P = 0.02). MDD (1.16, P = 7×10^−11^) and ADHD (1.09, P = 1×10^−4^) were also associated with CAD. Weighted-median estimates were consistent, MR-Egger intercepts did not indicate directional pleiotropy (P ≥ 0.08, except PTSD–niHF, P = 0.03), and estimates were similar after approximate Steiger filtering and outlier removal (Figure 4E). SCZ and BIP showed no association with HF or CAD. Unexpectedly, MDD liability was also associated with HCM (OR 1.28, P = 0.001) and DCM-Jurgens (1.25, P = 6×10^−4^), without a corresponding genetic correlation; like the MDD–HF estimate they were heterogeneous, and we treat all three as exploratory (Figure 4D; Supplementary Table S7). Otherwise, no trait was Bonferroni-significant for niHFrEF or DCM (Figure 4D).

**Figure 4.**
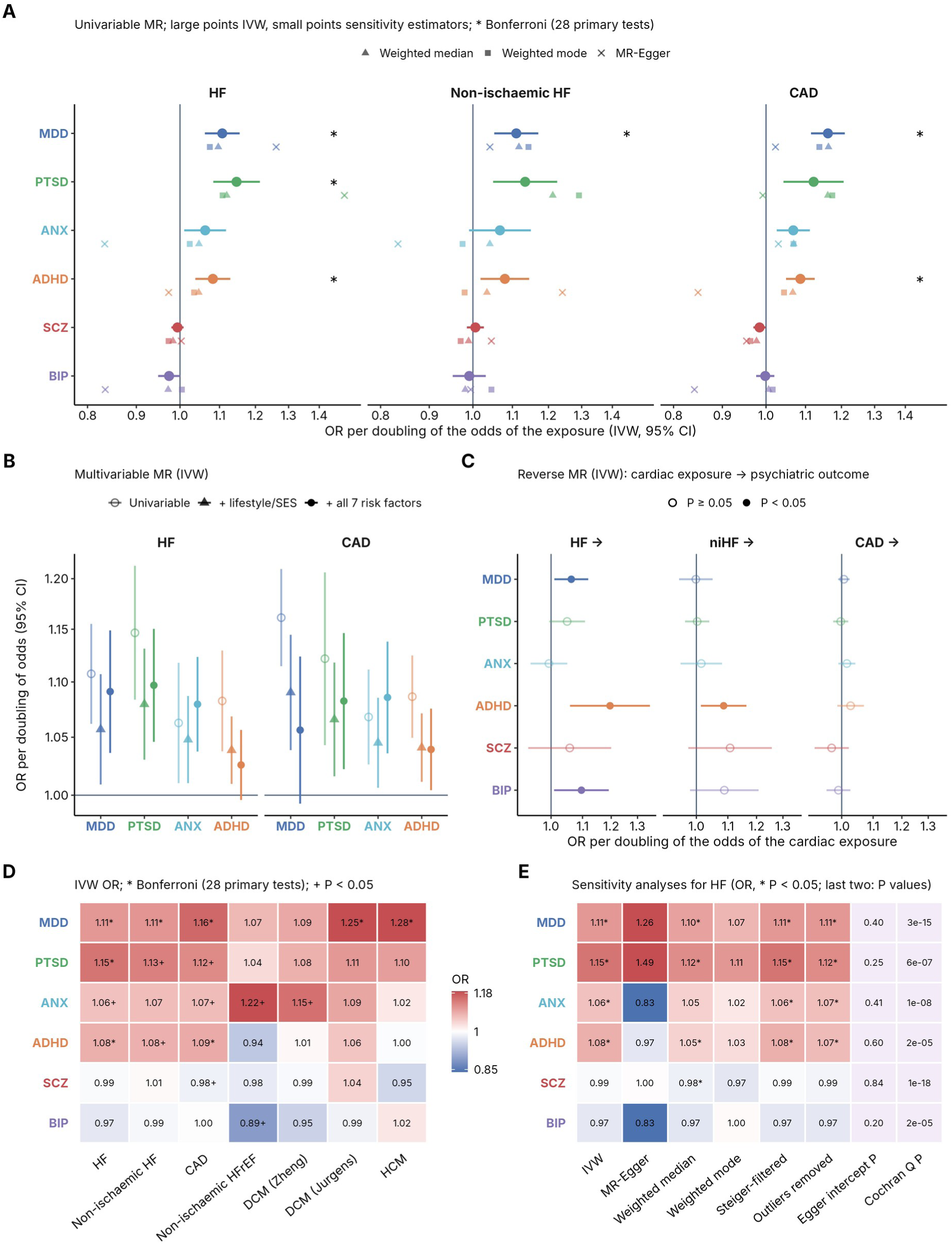
Mendelian randomization. (A) Univariable MR of six psychiatric traits on HF, non-ischaemic HF and CAD: inverse-variance weighted (IVW) estimates with 95% CI (large symbols) and weighted-median, weighted-mode and MR-Egger estimates (small symbols); * Bonferroni-significant among 28 primary tests. (B) Univariable and exploratory multivariable MR (IVW) of MDD, PTSD, anxiety and ADHD on HF and CAD, adjusted for the lifestyle/socioeconomic group or for all seven risk factors (conditional F 1.4–4.5). (C) Reverse MR of HF, non-ischaemic HF and CAD on the six psychiatric traits (filled symbols, P < 0.05; none significant after correction for 18 tests). (D) IVW estimates for the six psychiatric traits across seven cardiac disease outcomes (* Bonferroni-significant among 28 primary tests; + P < 0.05). (E) Sensitivity analyses for HF: IVW, MR-Egger, weighted median, weighted mode, approximate Steiger-filtered and outlier-removed estimates (* P < 0.05), with P values of the MR-Egger intercept and Cochran’s Q. OR per doubling of the odds of the exposure.

In exploratory MVMR (Figure 4B; Supplementary Table S8), associations of the internalising disorders with HF persisted after adjustment for all seven risk factors (MDD OR 1.09, 95% CI 1.04–1.15, P = 0.001; PTSD 1.10, 1.05–1.15, P = 2×10^−4^; ANX 1.08, 1.04–1.12, P = 2×10^−4^), as did those of PTSD and ANX with CAD (both OR 1.08–1.09, P ≤ 0.007), whereas the ADHD–HF association was attenuated to OR 1.03 (1.00–1.06, P = 0.09). Modelled jointly with all risk factors, MDD remained associated with HF (OR 1.08, P = 0.005) while ADHD did not (OR 1.02, P = 0.33). Conditional F-statistics were low (MDD 3.6, PTSD 2.8, ANX 2.5 and ADHD 1.6 with all risk factors; for HF in the joint MDD–ADHD model, 8.0 and 5.2 without and 2.8 and 1.4 with all risk factors), so these estimates may be biased in either direction: the internalising estimates do not establish independent direct effects, nor does the ADHD estimate exclude one. In reverse MR (Figure 4C), HF liability was nominally associated with ADHD (OR 1.20, P = 0.008), MDD (1.06, P = 0.03) and BIP (1.10, P = 0.04); none survived correction for 18 tests.

### 3.5 Shared loci

Across 635 regions, twenty-two psychiatric–HF colocalisations with PP.H4 > 0.5 were identified in 19 distinct regions, eight with PP.H4 ≥ 0.80 (Figure 5A; Supplementary Table S10). Half (11/22) also colocalised with BMI (8) or smoking (3) (Figure 5B). Two loci had PP.H4 ≥ 0.80, QTL support and no sharing with BMI or smoking: 2q33.1, where MDD and HF colocalised (PP.H4 = 0.89; 0.795 under the conservative prior; lead variant rs55677233; Figure 5C) with SPATS2L eQTLs in atrial appendage (GTEx) and TOPCHeF left ventricle, and 3p21.31, where PTSD and HF colocalised (0.88; 0.790; rs6766836) with RNF123 QTLs in blood, adipose and brain and an MST1R eQTL in atrial appendage. Pairwise colocalisation does not establish a variant shared by trait, expression and HF; SuSiE was assessable at two loci only.

**Figure 5.**
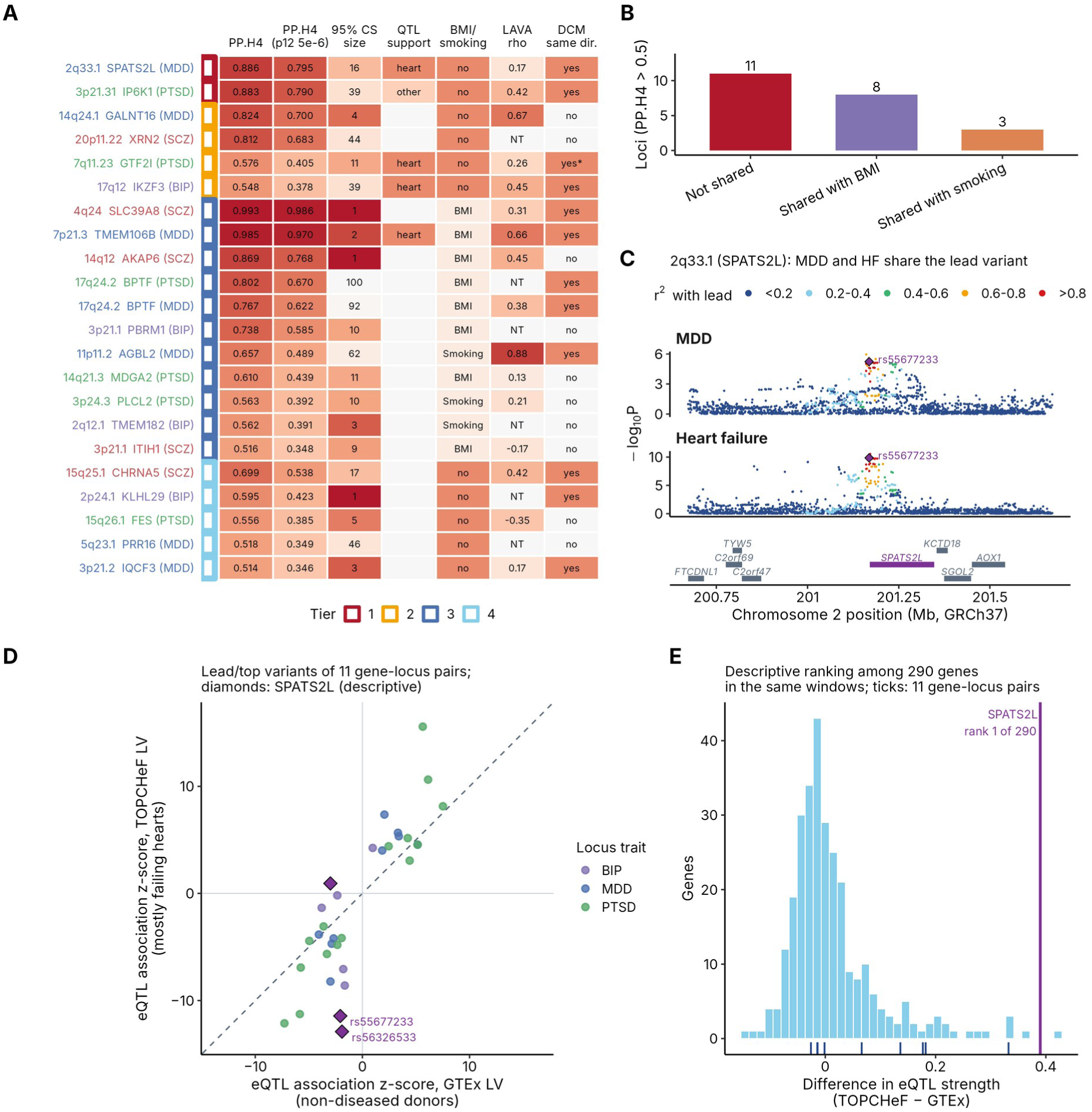
Locus-level evidence and cross-resource left-ventricular eQTL comparison. (A) Evidence matrix for 22 psychiatric–HF colocalising loci (PP.H4 > 0.5), ordered by tier: PP.H4 under default and conservative priors (≥ 0.80 stronger, 0.50–0.80 exploratory), 95% credible-set size, QTL colocalising with both traits (heart, GTEx atrial appendage or left ventricle or TOPCHeF left ventricle; other, other tissues; genes and tissues in Supplementary Table S10), colocalisation with BMI or smoking, local genetic correlation (LAVA; NT, not testable) and association with DCM in the same direction (*variant absent from one DCM study). (B) Loci shared or not shared with BMI or smoking. (C) Regional association at 2q33.1 for MDD and HF (all variants in the colocalisation window), coloured by LD (r², 1000 Genomes European) with the lead variant rs55677233 (diamond), with protein-coding genes below. (D) eQTL association z-scores in GTEx (non-diseased donors) and TOPCHeF (predominantly failing hearts) left ventricle at the lead and top variants of 11 gene–locus pairs (9 unique genes), coloured by the psychiatric trait of the locus; SPATS2L variants as diamonds; dashed line, identity. (E) Difference in lead-eQTL strength for SPATS2L ranked among 290 genes in the same windows (descriptive, not a significance test); ticks mark the 11 gene–locus pairs. Locus-level analyses covered MDD, PTSD, SCZ and BIP.

### 3.6 SPATS2L eQTL association evidence is stronger in TOPCHeF than in GTEx left ventricle

Of 11 gene–locus pairs (9 unique genes), four had eQTLs detected in both resources with concordant z-scores (GTF2IRD2, GTF2I, MST1R and ENSG00000265055), five, including SPATS2L, reached the detection threshold only in TOPCHeF, one was inconclusive and one was detected in neither (Figure 5D–E; Supplementary Table S11). At rs55677233 the SPATS2L eQTL association z-score was −2.07 in GTEx and −11.45 in TOPCHeF, with the same direction of association. In TOPCHeF, pairwise colocalisation supported sharing with MDD and HF (PP.H4 = 0.83 and 0.82); the corresponding GTEx values were 0.12 and 0.20. The rs55677233 C allele, which increases risk of both MDD and HF, was associated with lower SPATS2L expression in both resources. These descriptive cross-resource findings do not establish a difference in effect size or disease-state-specific regulation.

## 4. Discussion

Three findings stand out. First, the genetic overlap between psychiatric disorders and HF is carried by an internalising factor rather than by psychotic liability. Second, the overlap between ADHD and HF, the strongest pairwise correlation, is largely attenuated by adiposity, smoking, education, glycaemia and inflammation, whereas in the same joint model the internalising association is attenuated less (31% for HF, 22% for CAD); exploratory MVMR pointed the same way. Third, the overlap follows a gradient across cardiac phenotypes — strong for HF and CAD, weaker for non-ischaemic HFrEF and DCM, and not detected for HCM and cardiac structure — which is more consistent with atherosclerotic and metabolic than with primary myocardial pathways, without excluding the latter.

Our results extend the report by Yan et al. (2026), who found the strongest genetic correlation with HF for ADHD. We replicate this estimate (*r_g_* = 0.38) but show that the ADHD association is strongly attenuated by risk factors, consistent with its genetic correlations with smoking, BMI and lower education, polygenic score findings (Bergstedt et al., 2026) and MR mediation studies (Zheng and Cai, 2025; Lin et al., 2026; Liu et al., 2026). Modelling both dimensions jointly additionally shows that internalising liability is attenuated less. Because adjustment is not mediation analysis and weak conditional instruments can bias MVMR in either direction, we cannot say whether these factors are mediators or confounders, how much HF risk their modification would remove, or whether a residual ADHD effect exists. The nominal reverse MR association with ADHD did not survive correction.

Internalising liability, by contrast, retained a conditional association after adjustment for seven risk factors, and depression, PTSD and anxiety each remained associated with HF in exploratory MVMR. This extends the attenuation-but-persistence pattern reported for depression (Bergstedt et al., 2024) and PTSD (Lukas et al., 2025); unlike in Bergstedt et al., where loneliness drove much of the attenuation, we did not adjust for psychosocial factors that are plausibly part of internalising liability itself. The residual association does not identify a specific pathway; candidates include autonomic, neuroendocrine or inflammatory pathways beyond CRP, sleep, inactivity, health-care behaviour or pleiotropy at loci such as 2q33.1 and 3p21.31.

The phenotype gradient is relevant to mechanism but not decisive. Associations with HF and CAD did not differ significantly, those with niHFrEF and DCM were weaker and largely attenuated by risk factors, and those with HCM and CMR traits were not detected. Because these phenotypes differ in power, definition and selection, null correlations do not exclude tissue-, cell- or stage-specific myocardial mechanisms, and the MR associations of MDD with HCM and DCM-Jurgens remain unexplained; a myocardial contribution is a hypothesis to test rather than one excluded.

The inverse conditional association of PSY with HF and CAD arises because SCZ and BIP correlate with INT but not with HF; it was largely attenuated by lifestyle and socioeconomic factors. The excess cardiovascular risk observed in schizophrenia and bipolar disorder may therefore reflect treatment, lifestyle and health-care factors more than shared genetic liability.

At 2q33.1, also highlighted by Yan et al., the SPATS2L eQTL tagged by the MDD–HF lead variant showed weak association evidence in GTEx but strong evidence in TOPCHeF left ventricle. Because TOPCHeF mixes failing and non-failing hearts and differs from GTEx in sampling, processing, covariates and cellular composition, this does not demonstrate disease-state-specific regulation; the locus also contains NIF3L1 (splicing QTL) and SGOL2, so the causal gene remains uncertain. Locus-level analyses did not include ANX or ADHD and therefore do not test the INT–ADHD contrast.

### 4.1 Limitations

First, all analyses were restricted to European ancestry. Second, adjustment in a genetic covariance model is not mediation analysis, may be affected by collider bias and yields statistical attenuation, not the share of risk that intervention would remove; education in particular is not a clinical target. Third, conditional instruments in MVMR were weak, which can bias estimates in either direction; conditional F assumed no covariance between exposure estimates, which partial sample overlap (UK Biobank contributes to several GWAS) may violate, and Steiger filtering approximated variance explained for binary traits. Fourth, the risk factors are imperfect genetic proxies, and physical activity, sleep, alcohol and lipids were not included. Fifth, the HERMES subtypes are nested, the two DCM GWAS may share cohorts, and niHFpEF and GLS lacked sufficient heritability. Sixth, GTEx and TOPCHeF differ in more than disease status. Seventh, the GWAS were sex-combined. Finally, MR estimates for binary exposures reflect genetic liability rather than diagnosis or treatment (Burgess and Labrecque, 2018), and no functional validation was performed.

## 5. Conclusions

Internalising liability retains a conditional genetic association with HF and CAD after adjustment for seven established risk factors, with consistent but exploratory multivariable MR evidence, whereas the ADHD–HF association is largely attenuated by adiposity, smoking and related risk factors. The gradient across cardiac phenotypes is more consistent with atherosclerotic and cardiometabolic than with primary myocardial routes, a hypothesis that needs direct testing. Whether the residual internalising association reflects modifiable biology remains to be established.

## Supporting information

STROBE-MR checklist

## Data Availability

All GWAS summary statistics used in this study are publicly available from the sources listed in Supplementary Table S1. Analysis code and derived result tables are available at Zenodo (https://doi.org/10.5281/zenodo.24480647).

## Declarations

### Funding

This work was supported by the Beijing University of Chinese Medicine “Unveiling the Leadership” Youth Project (2024-JYB-JBZD-020) and the Beijing University of Chinese Medicine New Faculty Start-up Fund (2022-JYB-XJSJJ-074), both awarded to Jiqiu Hou. The funders had no role in the study design; in the collection, analysis and interpretation of data; in the writing of the report; or in the decision to submit the article for publication.

### Declaration of competing interest

The authors declare no competing interests. No author or author institution has received payments or services from a third party in the past 36 months that could be perceived to influence, or give the appearance of potentially influencing, the submitted work.

### CRediT authorship contribution statement

Jiqiu Hou: Conceptualization, Methodology, Software, Formal analysis, Visualization, Writing – original draft. Liqiang Zhan: Methodology (optimisation and updating of the analysis plan), Writing – review & editing. Junqing Wang: Writing – original draft. Yuze Ma: Validation (data checking), Writing – review & editing. Haibin Zhao: Conceptualization (research direction), Methodology (study design), Writing – review & editing.

### Data availability

All GWAS summary statistics are publicly available from the sources listed in Supplementary Table S1, including the TOPCHeF QTL (Murray, 2026) and CMR (Zhao, 2021) summary statistics on Zenodo. Analysis code (written with assistance from Claude [Anthropic] and reviewed and verified by the authors) and derived result tables are available at Zenodo (https://doi.org/10.5281/zenodo.24480647).

### Declaration of generative AI and AI-assisted technologies in the manuscript preparation process

During the preparation of this work the authors used Claude (Anthropic) to assist with drafting and language editing of the manuscript. After using this tool, the authors reviewed, verified and edited the content as needed and take full responsibility for the content of the published article.

## Acknowledgements

We thank the HERMES Consortium for sharing the heart failure GWAS summary statistics, and the investigators and participants of the PGC, CARDIoGRAMplusC4D, GSCAN, SSGAC, DIAMANTE, GIANT, ICBP, GTEx and TOPCHeF studies.

## Notes

### Competing Interest Statement

The authors have declared no competing interest.

### Author Declarations

This study used ONLY openly available, de-identified GWAS and QTL summary statistics; no individual-level data were accessed. All datasets were openly available before the initiation of the study from the sources listed in Supplementary Table S1, including the Psychiatric Genomics Consortium download page (https://pgc.unc.edu/for-researchers/download-results/), the HERMES Consortium summary statistics (Cardiovascular Disease Knowledge Portal, https://cvd.hugeamp.org/downloads.html), the NHGRI-EBI GWAS Catalog (https://www.ebi.ac.uk/gwas/), the GTEx Portal (https://gtexportal.org), and Zenodo (TOPCHeF eQTL: https://doi.org/10.5281/zenodo.21382723; cardiac MRI: https://doi.org/10.5281/zenodo.7239166).

