## Supplementary Methods for "Transdiagnostic genetic overlap between psychiatric disorders and heart failure: internalising liability beyond cardiometabolic and lifestyle risk factors"

#### S1. Harmonisation of summary statistics

Each GWAS was filtered to minor allele frequency $\geq 0.01$ (where available), INFO $\geq 0.8$ (where available) and per-variant sample size $\geq 70\%$ of the maximum, restricted to HapMap3 SNPs and aligned to the HapMap3 reference allele; strand-ambiguous mismatches were removed. For case–control traits the effective sample size, 4/(1/Ncases + 1/Ncontrols), or the per-variant effective N supplied by the study was used (for the PGC schizophrenia file the supplied value, which is half the effective N, was doubled). Variants without rsIDs (CAD, SBP) were matched on GRCh37 position. For educational attainment the SE not inflated by the LDSC intercept (SE_unadj) was used.

#### S2. Genomic SEM

Models were fitted with GenomicSEM 0.0.5 (usermodel, DWLS, std.lv = TRUE). The pre-specified fit criteria (script 27) were CFI $\geq 0.90$ and SRMR $\leq 0.10$; the measurement model also met the conventional CFI $\geq 0.95$ and SRMR $\leq 0.08$. In script 27 (measurement model, factor correlations, Q_trait and residual paths) indicator residual variances were constrained to be $> 0.001$; the constraint was not active (smallest residual variance, MDD, 0.0024) and was not specified in scripts 28, 30 and 31, whose measurement part was otherwise identical. Difference tests compared nested models fitted to the standardised genetic covariance matrix (S_Stand, V_Stand); small negative $\chi^2$ differences, which can arise for nested models in GenomicSEM, were set to zero (raw values in Supplementary Table S4c). In risk-factor models, each risk factor entered as an observed variable correlated with both factors; a fallback refit on the correlation matrix was specified for non-convergence but was not required. Attenuation ($1 - \beta\_adjusted/\beta\_unadjusted$) is a descriptive statistic of the fitted models; it is not a mediated proportion, and percentages for INT and ADHD are comparable only within the same model (outcome ~ INT + PSY + ADHD). Q_trait was evaluated against a Bonferroni threshold for 12 outcomes ($P < 0.0042$). Joint models (outcome ~ INT + PSY + ADHD, with and without all seven risk factors) were exploratory comparisons; no family-wise correction was pre-specified for them, and their P values are nominal.

### S3. Mendelian randomization

MR assumes that instruments (i) are associated with the exposure, (ii) are independent of confounders of the exposure–outcome relation and (iii) affect the outcome only through the exposure. Assumption (i) was assessed with F-statistics (and conditional F-statistics in MVMR); assumptions (ii) and (iii) cannot be tested directly and were probed with MR-Egger, weighted median and weighted mode estimators, heterogeneity statistics, Steiger filtering, outlier removal, reverse MR and MVMR adjustment for risk factors. Effects were reconstructed from Z-scores and sample sizes: for case–control traits, log-OR per SD of genotype = $2Z/\sqrt{N\text{eff}}$ (SE = $2/\sqrt{N\text{eff}}$); for continuous traits, SD per SD of genotype = $Z/\sqrt{N}$ (SE = $1/\sqrt{N}$). With both exposure and outcome on the log-odds scale, the Wald ratio equals the log-OR of the outcome per unit log-odds of the exposure, reported as OR per doubling of the odds ($\exp[\beta \times \ln 2]$). Instruments were clumped greedily in order of decreasing $\chi^2$ ($r^2 < 0.001$, 10 Mb) using genotypes of 489 European samples from 1000 Genomes phase 3 read directly from PLINK files. IVW used multiplicative random effects (residual SE scaled up when $> 1$), with P values and 95% CIs from the t distribution with $k - 1$ degrees of freedom (also for the Steiger-filtered and outlier-removed IVW estimates); MR-Egger was fitted after orienting variants to positive exposure effects, with $I^2GX$ reported and P values and 95% CIs from the t distribution with $k - 2$ degrees of freedom; weighted median and weighted mode (simple weights, bandwidth by modified Silverman rule) used 1,000 parametric bootstrap replicates for SEs. Steiger filtering retained variants explaining more variance in the exposure than in the outcome, with $r^2$ approximated as $Z^2/(Z^2 + N)$ on the observed scale; for binary traits this ignores case proportion, prevalence and liability-scale conversion, so the filter is a sensitivity analysis rather than a test of causal direction. Outliers were variants whose heterogeneity contribution exceeded the Bonferroni threshold. In MVMR, instruments were the union of genome-wide significant variants for all exposures, clumped jointly; P values and 95% CIs used the t distribution with $k - p$ degrees of freedom ($p$ exposures); conditional F-statistics followed Sanderson et al. (2021), assuming no covariance between exposure effect estimates. This assumption may be violated by sample overlap between exposure GWAS (e.g. UK Biobank); the LDSC sampling covariance used in genomic SEM is not propagated to MVMR. With conditional $F < 10$, weak-instrument bias in MVMR can act in either direction for each exposure, so MVMR estimates are exploratory. Reverse MR comprised 18 tests (3 cardiac exposures × 6 psychiatric outcomes).

#### S4. Colocalisation and evidence tiers

Regions were ±500 kb windows around genome-wide significant ($P < 5 \times 10^{-8}$) lead variants of the psychiatric trait or HF, merged where overlapping (635 regions across MDD, PTSD, SCZ and BIP). coloc.abf used $p1 = p2 = 1 \times 10^{-4}$ and $p12 = 1 \times 10^{-5}$ (sensitivity $p12 = 5 \times 10^{-6}$).

- Tier 1: PP.H4 ≥ 0.8 (default prior), no colocalisation with BMI or smoking, and a QTL (any tissue) colocalising with both traits (PP.H4 > 0.8) or SMR significant for both with HEIDI P > 0.01.
- Tier 2: PP.H4 ≥ 0.8 without QTL support, or PP.H4 0.5–0.8 with QTL support; no colocalisation with BMI or smoking.
- Tier 3: psychiatric-trait or HF signal colocalises with BMI or a smoking trait (PP.H4 > 0.8).
- Tier 4: PP.H4 0.5–0.8 without QTL support, or SuSiE indicates distinct causal variants (PP.H3 > 0.8; 15q26.1).

DCM look-up: lead variant associated with dilated cardiomyopathy at $P < 0.05$ in the same direction as HF in Zheng 2024 or Jurgens 2024 (* variant absent from Zheng 2024). 3p21.1/3p21.2 (three rows) and 17q24.2 (two rows) are single genomic regions. PP.H4 > 0.5 is an exploratory threshold; eight of the 22 colocalisations reached PP.H4 ≥ 0.80 under the default prior, and none of the tier-1 loci did under the conservative prior (2q33.1, 0.795; 3p21.31, 0.790). QTL support is reported by gene, QTL type and dataset/tissue (Supplementary Table S10); "heart" denotes GTEx atrial appendage or left ventricle, or TOPCHeF left ventricle. Colocalisation was pairwise (trait–HF, trait–QTL, HF–QTL) and does not establish a single variant shared by all three traits or mediation through expression. SuSiE-based colocalisation was assessable only where credible sets were found for both traits (two loci); elsewhere it was not assessable, which is not evidence of a single causal variant. At 15q26.1 (PTSD_rs7183988) SuSiE favoured distinct variants (PP.H3 = 0.92), in contrast to moderate single-variant support. Locus-level analyses covered MDD, PTSD, SCZ and BIP but not ANX or ADHD.

#### S5. Cross-resource left-ventricular eQTL comparison (GTEx versus TOPCHeF)

The comparison covered 11 gene–locus pairs (9 unique genes; BPTF and ENSG00000265055 each occur at two loci). For each pair, all variants within the colocalisation window were used for colocalisation and for the lead/top-variant comparisons. The z-score correlation was computed across variants with $|z| > 3$ in either resource (as implemented in script 29). An eQTL was considered detected in a resource if its smallest P in the window was $< 1 \times 10^{-5}$. At the GWAS lead and at the top eQTL variant of each resource we report the association z-scores, P values within each resource, allele-aligned direction and pairwise PP.H4. No formal test of a cross-resource difference was performed: the eQTL statistics come from covariate-adjusted regressions with different covariate sets (TOPCHeF: sex, age, disease group, cardiomyopathy type, 70 expression and 5 genotype principal components; GTEx: its own covariate set), so z-scores cannot be converted into comparable standardised effects without the full models, and cross-cohort comparison cannot identify genotype × disease-status interaction. The approximate correlations $r = z/\sqrt{(z^2 + N - 2)}$ in Supplementary Table S11b are retained for transparency as unvalidated descriptive quantities. Differences in lead-eQTL strength were ranked among the 290 genes with eQTL statistics in both resources in the same windows; this ranking is descriptive and is not a null distribution for a cross-resource difference. Classes: shared (detected in both and z-score correlation $\geq 0.8$); distinct (detected in both, correlation $< 0.5$); detected only in TOPCHeF or only in GTEx (the threshold was reached in one resource only, which does not show that the eQTL is absent in the other or that the resources differ); not detected (neither); otherwise inconclusive. Counts refer to gene–locus pairs. TOPCHeF sample size: the resource reports 516 individuals with paired DNA and RNA, of whom 448 (316 failing, 132 non-failing) are described for the disease-group analyses; the exact number entering the QTL model is not stated (Zenodo 10.5281/zenodo.21382723, v2; Murray et al., 2026). TOPCHeF combines failing and non-failing hearts and adjusts for disease group; differences from GTEx therefore reflect cohort composition, tissue procurement, processing and cellular composition as well as disease state.
