## Supplementary material for "Transdiagnostic genetic overlap between psychiatric disorders and heart failure: internalising liability beyond cardiometabolic and lifestyle risk factors": STROBE-MR checklist

Skrivankova et al., JAMA 2021;326:1614–1621. Locations refer to sections of the manuscript (main text, MS), Supplementary Methods (SM) and Supplementary Tables (ST).

| Item | Topic | Recommendation (abridged) | Where reported |
| --- | --- | --- | --- |
| 1 | Title and abstract | Indicate MR as the study design in the title and/or abstract | Abstract (Methods) |
| 2 | Background | Explain the scientific background and rationale | MS 1 |
| 3 | Objectives | State specific objectives and hypotheses | MS 1 (final two paragraphs) |
| 4a | Study design | Present key elements of the design | MS 2.1, 2.5; Figure 1A |
| 4b | Data sources | Describe data sources, setting, participants, ancestry | MS 2.1; ST S1 |
| 4c | Exposures, outcomes, covariates | Describe each variable and its definition | MS 2.1; ST S1 |
| 4d | Genetic variants | Describe how variants were selected, QC, clumping | MS 2.5; SM S1, S3 |
| 4e | Sample overlap | Describe overlap between samples | MS 2.5; ST S2b (LDSC intercepts); MS 4.1 |
| 5 | Assumptions | Explicitly state the IV assumptions | SM S3 |
| 6a | Main analysis | Describe how genetic associations were combined (IVW, MRE) | MS 2.5; SM S3 |
| 6b | Scale | Describe scale of estimates and units | MS 2.5 (OR per doubling of odds); SM S3 |
| 6c | Proportion of variance / strength | Report F-statistics | MS 3.4; ST S7b, S8 |
| 6d | Multiple testing | Describe correction | MS 2.5 (Bonferroni, 28 primary tests; 18 reverse-MR tests) |
| 6e | Missing data, proxies | Describe handling of missing variants | SM S3 (no proxies; HapMap3 SNPs present in exposure and outcome) |
| 7 | Assessment of assumptions | Describe methods used to assess assumptions | MS 2.5; SM S3 |
| 8 | Sensitivity analyses | Describe sensitivity and additional analyses | MS 2.5 (Egger, WM, mode, Steiger, outliers, reverse MR, exploratory MVMR); SM S3 |
| 9a | Software | Report software and versions | MS 2.7 |
| 9b | Pre-registration | State whether the study was pre-registered | MS 2.1 (pre-specified, not publicly pre-registered) |
| 10 | Descriptive data | Report numbers and | ST S1, S2 |

| | | | |
|---|---|---|---|
| | | characteristics of samples | |
| 11a | Main results | Report MR estimates with CI | MS 3.4; Figure 4; ST S7, S7b, S8, S12 |
| 11b | Absolute risk / interpretable scale | Translate estimates to interpretable scale | MS 2.5, 3.4 (OR per doubling of odds) |
| 11c | Reverse direction | Report reverse MR if done | MS 3.4; Figure 4C |
| 11d | Related analyses | Report related analyses (genetic correlation, colocalisation) | MS 3.1–3.3, 3.5 |
| 12 | Assessment of assumptions | Report heterogeneity, pleiotropy tests | MS 3.4; ST S7, S7b |
| 13 | Sensitivity analyses | Report results of sensitivity analyses | MS 3.4; Figure 4A, 4E; ST S7 |
| 14 | Key results | Summarise key results | MS 4 (first paragraph) |
| 15 | Limitations | Discuss limitations including weak instruments, pleiotropy, overlap | MS 4.1 |
| 16 | Interpretation | Give a cautious overall interpretation | MS 4, 5 |
| 17 | Generalisability | Discuss generalisability | MS 4.1 (European ancestry; sex-combined) |
| 18 | Funding | Describe sources of funding | Declarations |
| 19 | Data and data sharing | Provide data and code availability | Declarations (Data availability) |
| 20 | Conflicts of interest | Declare conflicts | Declarations |
